# LUMEN: Longitudinal Unified Multimodal Foundation Learning with Explainable Integration across Imaging, Wearables, and Genomics

**DOI:** 10.64898/2026.11.28.26368093

**Authors:** Ruiying Liu, Dingyi Zhang, Yun Wang

## Abstract

**Purpose:** Multimodal biomedical data provide complementary information about human health and development, but longitudinal integration remains challenging when modalities differ in structure, are acquired at irregular visits, and are incompletely observed. We introduce **LUMEN**, a longitudinal unified multimodal foundation learning framework that integrates imaging, wearable, and genomic data.

**Approach:** Modality-specific encoders are first pretrained for structural MRI, resting-state functional connectivity, BOLD time series, wearable measurements, and genome-wide variation, enabling each modality to retain its native spatial, temporal, or genomic structure. The learned representations are subsequently integrated through a longitudinal multimodal fusion module that summarizes available visits within each modality and fuses information across modalities under incomplete observations. We pretrained and evaluated LUMEN using longitudinal data from 11,865 participants in the Adolescent Brain Cognitive Development Study, with additional lifespan neuroimaging data used for modality-specific pretraining. Prospective prediction was evaluated for body mass index, general cognitive ability, internalizing symptoms, externalizing symptoms, and substance-use initiation.

**Results:** LUMEN was evaluated for prospective forecasting of later outcomes from earlier longitudinal multimodal observations. Compared with matched single-modality models and existing foundation-model baselines, multimodal LUMEN achieved the strongest performance for most outcomes, including general cognitive ability (*R*^2^ = 0.276) and substance-use initiation (AUROC = 0.617). For BMI, the LUMEN structural MRI encoder achieved the best performance (*R*^2^ = 0.378). Exact Shapley attribution, leave-one-modality-out analysis, and demographic and socioeconomic sensitivity analyses further characterized modality contributions, robustness to missing inputs, and predictive information beyond measured covariates.

**Conclusions:** We provides a unified longitudinal representation across imaging, wearable, and genomic data while accommodating incomplete modality and visit availability. Its combination of prospective prediction, modality attribution, missing-modality evaluation, and covariate-adjusted sensitivity analysis enables both predictive and interpretable assessment of heterogeneous longitudinal biomedical data.

## 1 Introduction

Longitudinal monitoring is critical for characterizing trajectories of human health and development. Adolescence is a particularly dynamic period, marked by extensive neural and hormonal reorganization alongside substantial changes in physical maturation, cognition, emotion, mental health, and behavior.^1–6^ Foundation models use large-scale self-supervised pretraining to learn transferable representations that can be adapted to diverse downstream tasks with limited task-specific supervision.^7, 8^ Multimodal foundation models extend this framework by integrating medical imaging, wearable measurements, and genomic data to capture complementary neural, physiological, behavioral, and inherited characteristics.^9^ However, longitudinal multimodal foundation learning remains underexplored, particularly in settings where the availability of modalities and assessment visits varies across participants.

Recent modality-specific foundation models have demonstrated the value of self-supervised pretraining for learning transferable representations across diverse downstream applications. Structural MRI models learn transferable representations of brain anatomy through large-scale volumetric pretraining and masked reconstruction,^10, 11^ while functional neuroimaging models capture complementary information from connectivity networks and regional BOLD dynamics using graph-based, masked-prediction, and joint-embedding objectives.^12–15^ Beyond neuroimaging, wearable foundation models learn behavioral and physiological rhythms from continuous sensor measurements,^16^ and genomic foundation models learn sequence-context representations that can characterize the functional consequences of genetic variation.^17^ Although these approaches have advanced representation learning within individual domains, they generally produce modality-specific embeddings and do not provide a unified account of multimodality interact across development.

Multimodal learning has been increasingly explored to integrate complementary information across heterogeneous biomedical data sources. Existing approaches have combined distinct neuroimaging modalities, including structural and functional MRI,^18^ and have also extended multimodal fusion beyond imaging by jointly modeling medical images with physiological signals such as electrocardiography.^19^ Recent work has extended these strategies to longitudinal settings by incorporating temporal information into multimodal patient representations.^20^ However, most existing approaches remain focused on a limited set of imaging or clinical modalities, and few jointly model brain structure, brain function, wearable-derived behavioral and physiological measurements, and genome-wide variation within a unified longitudinal representation. Incomplete modality availability has also been considered in prior work,^19, 21^ but the combined challenges of missing modalities and irregular visit availability across participants remain insufficiently addressed. In addition, the relative contribution and redundancy of individual modalities are not routinely quantified, and the persistence of multimodal associations after adjustment for demographic and socioeconomic covariates has received limited attention.

To address these challenges, we introduce **L**ongitudinal **U**nified **M**ultimodal learning with **E**xplainable i**N**tegration (**LUMEN**), a framework designed to learn unified representations from incomplete longitudinal imaging, wearable, and genomic data (Figure 1). LUMEN follows a two-stage hierarchical design. First, dedicated modality-specific encoders learn representations from five modalities spanning four data domains: structural brain anatomy from structural MRI; functional brain organization and dynamics from resting-state functional connectivity and BOLD time series; digital health patterns from Fitbit-derived measurements; and genomic variation from genome-wide SNP data. Each encoder is pretrained using self-supervised objectives adapted to the structure of its input, including masked reconstruction and contrastive learning, thereby preserving modality-specific spatial, temporal, functional, and genomic information. Second, the learned representations are projected into a shared token space and integrated through a longitudinal multimodal fusion module in. Within each modality, an attention-based aggregator first combines the available visit-level representations into a single longitudinal modality summary. The summaries from all available modalities are then processed jointly with a learnable fusion token by a crossmodal Transformer, whose final fusion-token state serves as the unified participant-level representation. The fusion module is pretrained by reconstructing masked modality–visit representations from the fused participant representation, encouraging it to capture both temporal dependencies and complementary relationships across modalities. Consequently, available modalities and visits can provide contextual information for missing observations without requiring complete data or downstream phenotype labels.

**Fig 1.**
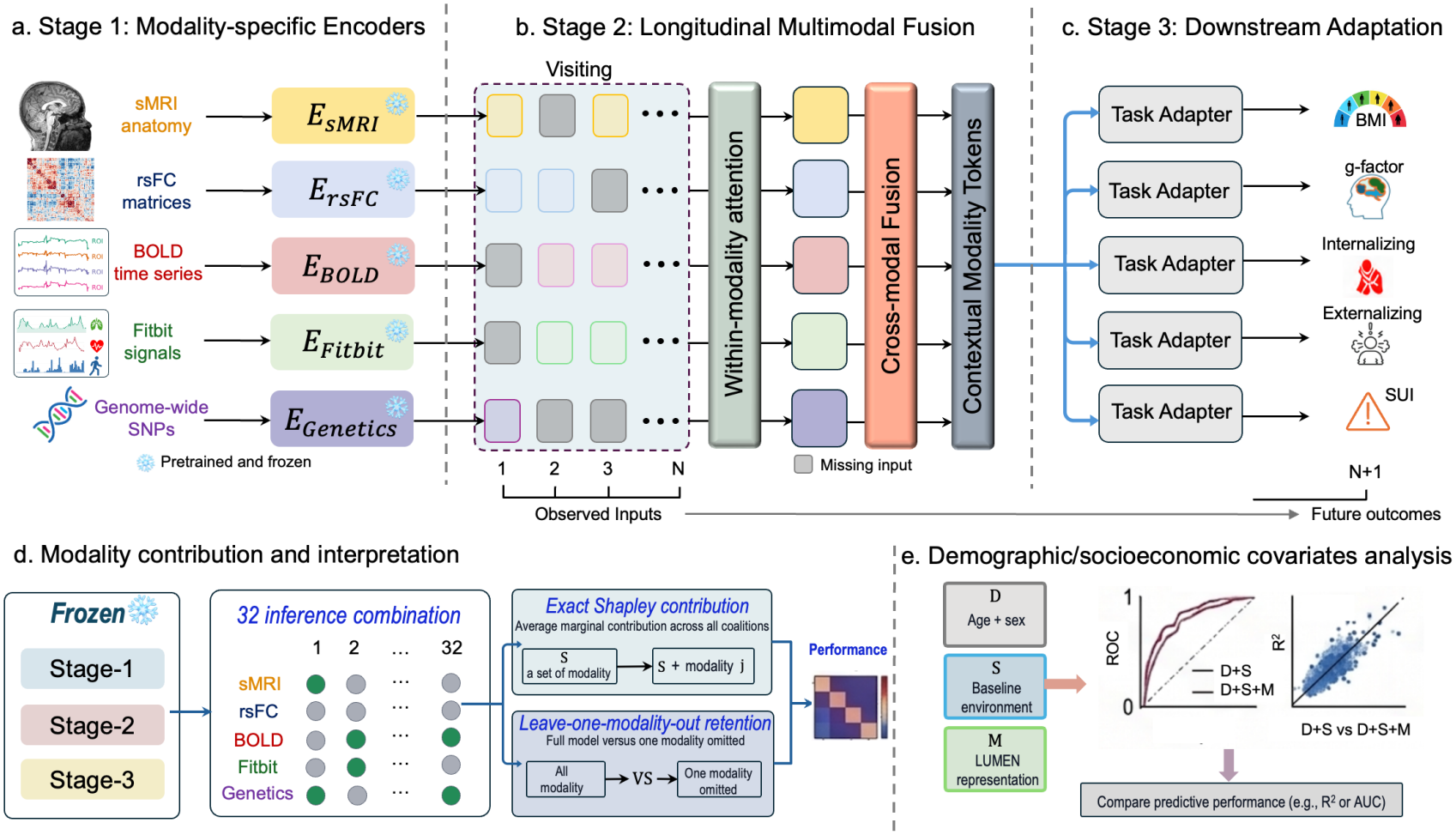
Overview of the proposed LUMEN framework. (a) Modality-specific encoders learn representations from imaging, wearable, and genomic data. (b) Longitudinal multimodal fusion integrates available visits and modalities into a unified participant representation. (c) Task adapters support downstream prediction. (d) Shapley attribution and leave-one-modality-out analysis quantify modality contributions. (e) Sensitivity analysis evaluates performance beyond demographic and socioeconomic covariates.

We pretrained and evaluated LUMEN using longitudinal data from 11,865 participants in the Adolescent Brain Cognitive Development Study (ABCD),^22^ supplemented by additional lifespan neuroimaging datasets for modality-specific pretraining. The learned representations were evaluated across physical, cognitive, behavioral, and mental-health outcomes, including body mass index, general cognitive ability, internalizing symptoms, externalizing symptoms, and substance-use initiation. In prospective prediction from earlier multimodal observations, LUMEN achieved the strongest overall performance compared with matched single-modality models and existing single-modality and multimodal foundation methods, demonstrating that its shared representation captures developmentally informative signals beyond those available from any individual modality. Beyond predictive benchmarking, we further examined the explainability of multimodal integration by quantifying how individual modalities and their combinations contributed to downstream predictions. Exact Shapley attribution^23^ quantified each modality’s marginal contribution across all possible modality coalitions, while leave-one-modality-out analysis assessed the extent to which the remaining modalities preserved performance when an input modality was unavailable. Finally, sensitivity analyses adjusting for demographic and socioeconomic covariates evaluated whether the multimodal representation provided predictive information beyond age, sex, household income, caregiver education, financial hardship, and neighborhood Area Deprivation Index.^24^ Together, these analyses provide a systematic evaluation of predictive performance, modality-specific contribution, robustness to missing modalities, and sensitivity to demographic and socioeconomic context.

## 2 Materials and Method

We propose LUMEN, a self-supervised framework for learning unified representations from incomplete longitudinal multimodal data (Figure 1). The framework follows a two-stage hierarchical design. **(1) Modality-specific encoders** are independently pretrained without downstream phenotype labels to learn compact representations of structural MRI, resting-state functional connectivity, BOLD time series, Fitbit-derived wearable data, and genome-wide genetic variation. **(2)**

**Longitudinal multimodal fusion** maps these modality-specific representations into a shared latent space, aggregates information across available visits within each modality, and integrates the resulting summaries through a learned fusion mechanism to derive a unified participant-level representation. The fused tokens form a compact representational bottleneck that is explicitly trained to reconstruct the masked modality-specific latent representations, thereby encouraging the shared space to preserve complementary structural, functional, digital, and genomic information. This design enables downstream prediction while accommodating heterogeneous modality availability and irregular longitudinal observations across participants.

### 2.1 Modality-specific Encoders

The modality-specific encoder stage is designed to capture complementary information within each data source while preserving its native spatial, temporal, or genomic structure in Figure 1.a. Depending on the modality, representation learning emphasizes multi-scale anatomical context, masked reconstruction, or contrastive consistency across alternative views of the same observation. For participant *i*, modality *m* ∈ M, and visit *v* ∈ V, an available observation *x*_*i,m,v*_ denote an available observation, is encoded by a modality-specific encoder *E*_*m*_ as

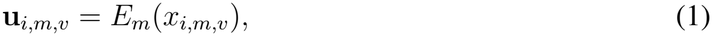

where *M* = {rsFC, BOLD, sMRI, Fitbit, Genetics} and 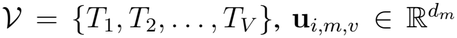 denotes the learned representation used in the subsequent longitudinal fusion stage.

The encoders are pretrained independently without downstream phenotype labels using objectives tailored to the characteristics of each modality. Structural MRI uses global–local masked image modeling to capture anatomical information at complementary spatial scales.^11, 25^ Resting-state functional connectivity extends masked autoencoding to symmetric connectivity matrices by jointly masking the corresponding ROI rows and columns and reconstructing the withheld connectivity profiles.^26^ For BOLD time series, masked region–time reconstruction is combined with contrastive learning using an NT-Xent objective across independently sampled windows from the same scan.^26, 27^ Fitbit-derived wearable data are pretrained with a related contrastive objective applied to independently masked views of the same protocol-aligned temporal sequence.^16, 27^ Genetics combines frozen Nucleotide Transformer sequence effects^17^ with dosage-weighted regional features and a Perceiver-style learned-latent bottleneck trained by masked regional reconstruction.^28^ After pretraining, the modality-specific decoders and projection heads are removed, and the pretrained encoders are retained to extract compact representations for longitudinal multimodal fusion. Detailed architectures and pretraining objectives are provided in Appendix B.1.

### 2.2 Longitudinal Multimodal Fusion

The longitudinal multimodal fusion stage hierarchically integrates the Stage-1 representations across visits and modalities while accommodating incomplete observations. Available visit-level representations are first summarized within each modality using multi-head attention, after which the resulting modality summaries are jointly processed by a cross-modal Transformer to derive a unified participant-level representation. Attention masks exclude unavailable observations at both levels, allowing the model to operate on variable longitudinal visit patterns and incomplete modality sets.^19, 21, 29^ A learnable fusion token provides a compact bottleneck that summarizes the available multimodal information into a task-independent representation for downstream prediction.^18^

#### Within-modality attention

We design a within-modality aggregation module to obtain a common representation from modality-specific features under incomplete and irregular visit availability. For participant *i*, the representation 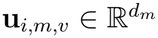 of modality *m* at visit *v* is mapped into a shared token space by a modality-specific linear projection 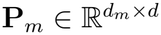 and augmented with learned modality and visit embeddings:

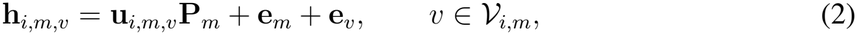

where **e**_*m*_, **e**_*v*_ ∈ ℝ^*d*^ denote the modality and visit embeddings, respectively. Visit-independent representations are assigned a learned neutral visit embedding. During self-supervised pretraining, the projected content of selected observations is replaced by a learned mask embedding, while the corresponding modality and visit embeddings are retained. Naturally unavailable visits are omitted from the sequence.

Let denote the sequence of available visit tokens 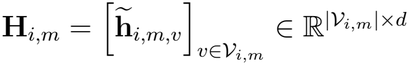 for modality *m*, where 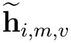 denote the resulting token after masking. A learned modality query **q**_*m*_ ∈ ℝ^1*×d*^ attends to this sequence to obtain a longitudinal modality summary. For attention head *a*, the query, key, and value representations are

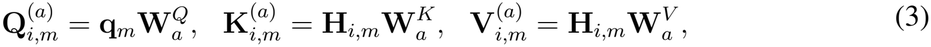

where 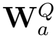, 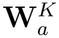, and 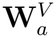 are learned projection matrices. The output of attention head *a* is

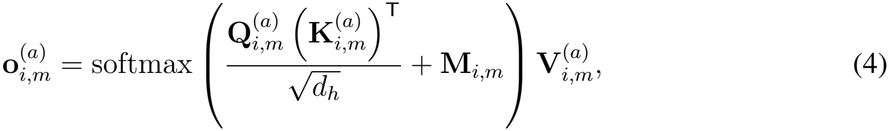

where *d*_*h*_ denotes the attention-head dimension and **M**_*i,m*_ is the attention mask, with entries of zero at valid positions and −∞ at padded positions. The outputs from all *A* attention heads are concatenated and linearly transformed to obtain the longitudinal modality summary:

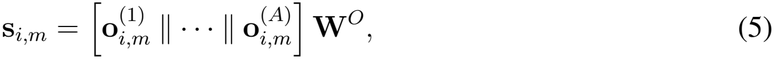

where ∥ denotes concatenation and **W**^*O*^ is the output projection matrix. The resulting vector **s**_*i,m*_ summarizes all available observations of modality *m* into a single modality token for subsequent cross-modal fusion.

#### Cross-modal fusion

The corresponding longitudinal modality summaries are combined with a learnable fusion token **f**_0_ to form the cross-modal input sequence:

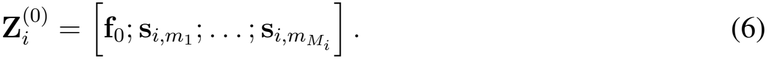

The sequence is processed by a Transformer encoder to model interactions among the available modalities. For minibatch processing, sequences are padded to a common length, and padded modality positions are excluded from attention using a modality-availability mask. The unified participant-level representation is obtained from the normalized fusion-token state at the final Transformer layer:

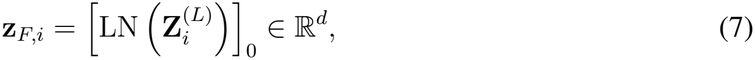

where *L* denotes the number of Transformer layers and the subscript 0 selects the output corresponding to the fusion token.

#### Self-supervised fusion objective

The fusion module is pretrained without downstream phenotype labels by reconstructing the Stage-1 representations of masked modality–visit observations. For a masked target from participant *i*, modality *m*, and visit *v*, the participant-level fusion representation is combined with learned modality and visit identity embeddings and passed through a shared decoder:

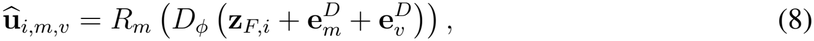

where *D*_*ϕ*_ denotes the shared reconstruction decoder, *R*_*m*_ is the modality-specific output head, and 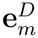 and 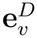specify the identity of the reconstruction target. Visit-independent targets use a neutral visit embedding.

For modality *m*, the reconstruction loss is evaluated over the corresponding set of masked targets Ω_*B,m*_ in minibatch B:

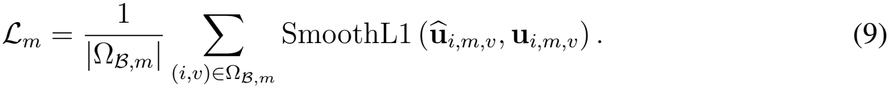

The overall fusion objective is computed by averaging the reconstruction losses across modalities represented among the masked targets:

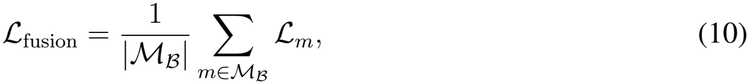

where *M*_*B*_ contains the modalities with at least one masked target in minibatch *B*. This modality-wise averaging prevents modalities with more observed visits or masked targets from disproportionately influencing optimization. Because the decoder receives only the participant-level fusion representation and the target identity embeddings, the reconstruction objective encourages **z**_*F,i*_ to retain complementary information across modalities and longitudinal observations. Detailed architectural settings, masking strategies, and training parameters are provided in Appendix B.2.

### 2.3 Use of generative artificial intelligence

OpenAI Codex (OpenAI, San Francisco, California, USA; accessed in 2026) was used to assist with debugging research code. All AI-assisted suggestions and code changes were reviewed and modified as needed by the authors.

## 3 Results

### 3.1 Datasets

#### Pretraining

LUMEN was pretrained using ABCD,^22^ supplemented with additional lifespan neuroimaging datasets. The ABCD cohort included 11,865 participants aged 8.3–11.3 years at baseline with follow-up assessments at Y2, Y4, and Y6. After quality control, the available data comprised 41,870 T1-weighted structural MRI scans, 32,945 resting-state fMRI scans, 17,145 task-fMRI BOLD scans, 6,532 eligible seven-day Fitbit windows, and genotype data from 11,670 participants.

The modality-specific encoders were pretrained independently using 35,757 T1-weighted scans, 26,426 functional-connectivity matrices of size 352 ×352, 13,753 BOLD scans represented by 366 regional time series, and 5,212 seven-day Fitbit windows arranged on a fixed grid of 168 hourly observations. Genetic pretraining included 9,337 participants and retained 447,259 variants organized into 1,759 chromosome-local regions. The modality-specific pretraining cohorts and input representations are summarized in Table 3 and Table 4. The Stage-2 fusion model integrated the resulting sMRI, rsFC, BOLD, Fitbit, and genome-wide genetic representations. Self-supervised fusion pretraining used all available representations from the Y0, Y2, Y4, and Y6 visits without requiring complete modality or visit coverage. Participants with at least two available modality–visit representations were retained, yielding 9,476 participants for training and 1,184 for validation. Data partitions were family-disjoint, while acquisition sites were represented across splits; thus, the evaluation controlled for familial overlap but did not assess site-held-out generalization.

**Table 1.** Prospective Y0/Y2/Y4-to-Y6 test performance. Continuous outcomes are reported using *R*^2^ and RMSE, and SUI using AUROC and AP. LUMEN-Frozen trains only the prediction head, whereas LUMEN-FT updates the fusion pretrained model when supported by validation performance. Blank entries denote incomplete experiments; **bold** indicates the best completed result.

|  |  | BMI |  | g-factor |  | Internalizing |  | Externalizing |  | SUI |  |
| Method | Input | *R*<sup>2</sup> | RMSE | *R*<sup>2</sup> | RMSE | *R*<sup>2</sup> | RMSE | *R*<sup>2</sup> | RMSE | AUROC | AP |
|---|---|---|---|---|---|---|---|---|---|---|---|
| BrainMVP | sMRI | 0.107 | 1.077 | 0.042 | 1.453 | −0.011 | 11.090 | −0.006 | 9.598 | 0.534 | 0.344 |
| BrainHarmonix-S | sMRI | 0.107 | 1.091 | 0.109 | 1.427 | −0.039 | 11.093 | −0.024 | 9.596 | 0.536 | 0.358 |
| LUMAN-S | sMRI | **0.378** | **0.899** | 0.218 | 1.313 | −0.004 | 11.053 | −0.009 | 9.611 | 0.560 | 0.346 |
| BrainGraph | rsFC | 0.013 | 1.132 | 0.102 | 1.407 | −0.005 | 11.058 | −0.006 | 9.598 | 0.519 | 0.326 |
| BrainMass | rsFC | 0.002 | 1.138 | 0.002 | 1.484 | −0.003 | 11.043 | −0.002 | 9.578 | 0.497 | 0.312 |
| LUMAN-rsFC | rsFC | 0.075 | 1.096 | 0.188 | 1.338 | −0.010 | 11.084 | −0.006 | 9.597 | 0.538 | 0.322 |
| BrainLM<sup>†</sup> | BOLD | 0.005 | 1.136 | 0.051 | 1.448 | −0.003 | 11.040 | −0.004 | 9.584 | 0.527 | 0.317 |
| BrainJEPA<sup>†</sup> | BOLD | 0.009 | 1.134 | 0.001 | 1.486 | −0.005 | 11.050 | −0.005 | 9.588 | 0.511 | 0.317 |
| BrainHarmonix-F | BOLD | 0.004 | 1.137 | 0.006 | 1.481 | −0.023 | 11.155 | −0.042 | 9.768 | 0.507 | 0.310 |
| LUMAN-BOLD | BOLD | 0.083 | 1.091 | 0.079 | 1.425 | −0.025 | 11.165 | −0.005 | 9.596 | 0.512 | 0.326 |
| LUMAN-Fitbit | Fitbit | 0.178 | 1.033 | 0.071 | 1.431 | 0.004 | 11.005 | −0.009 | 9.615 | 0.550 | 0.351 |
| GWAS-top-SNP | Genetics | 0.027 | 1.124 | 0.172 | 1.351 | 0.007 | 10.987 | 0.006 | 9.543 | 0.540 | 0.334 |
| LUMAN-Genetic | Genetics | 0.013 | 1.132 | 0.234 | 1.300 | 0.017 | 10.934 | −0.002 | 9.582 | 0.512 | 0.314 |
| BrainHarmonizer | sMRI+BOLD | 0.252 | 0.985 | 0.165 | 1.357 | −0.007 | 11.065 | −0.008 | 9.606 | 0.559 | 0.327 |
| LUMAN-Frozen | Multimodal | 0.296 | 0.956 | **0.276** | **1.263** | **0.029** | **10.867** | **0.021** | **9.468** | 0.605 | 0.380 |
| LUMAN-FT | Multimodal | 0.371 | 0.903 | **0.276** | **1.263** | **0.029** | **10.867** | **0.021** | **9.468** | **0.617** | **0.392** |

**Table 2.** Sensitivity analysis of the incremental predictive value of LUMEN representations after adjustment for demographic and socioeconomic covariates, including Area Deprivation Index, in the family-disjoint, site-balanced test partition.

| Outcome | Metric | *D* | *D* + *S* | *D* + *S* + *M* | Δ*V*<sub>**M\|D**,**S**</sub> (95% CI) |
|---|---|---|---|---|---|
| BMI | *R*<sup>2</sup> | 0.007 | 0.050 | 0.368 | 0.318 (0.261, 0.373) |
| g-factor | *R*<sup>2</sup> | −0.002 | 0.217 | 0.330 | 0.113 (0.084, 0.143) |
| Internalizing | *R*<sup>2</sup> | 0.014 | 0.024 | 0.035 | 0.011 (−0.011, 0.035) |
| Externalizing | *R*<sup>2</sup> | −0.003 | 0.011 | 0.031 | 0.019 (−0.0004, 0.039) |
| SUI | ROC AUC | 0.655 | 0.664 | 0.689 | 0.026 (−0.003, 0.057) |

**Table 3.** External T1-weighted datasets used for structural encoder pretraining. ABCD is excluded and reported separately in Table 4. Subject and scan counts describe the available structural pretraining data and are not downstream split counts.

| Dataset | Subjects | T1w scans | Age range (years) |
|---|---|---|---|
| ABIDE-I | 1,102 | 1,102 | 6–64 |
| ADHD-200 | 869 | 869 | 7–26 |
| BCP | 2,126 | 5,183 | 1–7 |
| HBN | 1,729 | 1,684 | 6–64 |
| HCP-A | 725 | 725 | 36–100 |
| HCP-D | 652 | 652 | 6–21 |
| HCP-YA | 1,061 | 10 | 22–35 |
| PING | 754 | 752 | 3–21 |
| Total | 9,018 | 10,977 | 1–100 |

**Table 4.** Samples used for ABCD modality-specific representation and cross-modal fusion learning. Counts distinguish model optimization from label-free validation; a scan or window is one visit-specific observation, whereas genetics is counted by participant.

| Modality | Unit | Training | Validation | Visits |
|---|---|---|---|---|
| sMRI | T1w | 24,780 | 3,025 | Y0, Y2, Y4, Y6 |
| rsFC | scan | 26,426 | 3,252 | Y0, Y2, Y4, Y6 |
| BOLD | scan | 13,753 | 1,689 | Y0, Y2, Y4, Y6 |
| Fitbit | seven-day window | 5,212 | 658 | Y2, Y4 |
| Genetics | participant | 9,337 | 1,169 | time invariant |

#### Downstream tasks

We evaluated LUMEN on a common cohort of 11,845 participants from the Adolescent Brain Cognitive Development Study across five outcomes: body mass index (BMI), general cognitive ability (*g*-factor), internalizing symptoms, externalizing symptoms, and substance-use initiation (SUI). Participants were assigned to family-disjoint training, validation, and held-out test partitions comprising 9,476, 1,184, and 1,185 participants, respectively (Table 5). Outcome-specific cohorts were formed within these fixed partitions according to label availability, and identical participants and splits were used to evaluate the multimodal and matched single-modality models. Prospective prediction used representations from Y0, Y2, and Y4 to predict outcomes measured at Y6.

**Table 5.** ABCD participants in the prospective downstream evaluation after task-specific year-6 outcome filtering.

| Outcome | Training | Validation | Test |
|---|---|---|---|
| BMI | 7,372 | 912 | 919 |
| General cognition | 6,831 | 855 | 852 |
| Internalizing | 7,487 | 930 | 933 |
| Externalizing | 7,489 | 930 | 933 |
| SUI | 6,979 | 859 | 881 |

### 3.2 Main results

Table 1 compares LUMEN with modality-matched representation-learning baselines under prospective Y0/Y2/Y4-to-Y6 prediction. Structural MRI performance was compared with foundation models including BrainMVP^10^ and BrainHarmonix-S.^18^ Functional neuroimaging baselines comprised task-specific encoders and foundation models, including BrainGraph,^12^ BrainMass,^13^ BrainLM,^14^ Brain-JEPA,^15^ and BrainHarmonix-F.^18^ Wearable performance was evaluated with LUMEN-Fitbit, while genomic performance was compared with phenotype-specific GWAS baselines, where top SNPs from published GWAS summary statistics^30–35^ were used in linear prediction models based on participant-level genotype dosages. Multimodal performance was assessed using both frozen and fine-tuned LUMEN representations. Multimodal performance was evaluated using both frozen and fine-tuned LUMEN representations. All visit-based methods used the same longitudinal prediction protocol and family-disjoint data partitions.

For continuous outcomes, performance was assessed using *R*^2^ and RMSE, whereas substance-use initiation was evaluated using AUROC and average precision. Among the completed experiments, the structural MRI encoder achieved the strongest BMI performance (*R*^2^ = 0.378), while the frozen multimodal representation performed best for general cognitive ability (*R*^2^ = 0.276), internalizing symptoms (*R*^2^ = 0.029), and externalizing symptoms (*R*^2^ = 0.021). Fine-tuning improved substance-use initiation prediction to an AUROC of 0.617 and an average precision of 0.392, while the frozen representation was retained for the remaining outcomes based on validation performance.

Across structural methods, the local LUMAN-S representation exceeded BrainMVP and the resample-only BrainHarmonix-S adaptation for BMI and general cognition across *R*^2^, Pearson *r*, and RMSE. LUMAN-rsFC exceeded the BrainGraph-style and BrainMass-style representations for BMI and cognition, while all completed rsFC-only models produced near-zero or negative *R*^2^ for the symptom outcomes. LUMAN-Genetic was the strongest completed single-modality method for general cognition and internalizing. The shared multimodal representation improved general cognition, internalizing, externalizing, and SUI beyond every completed single-modality comparison. The SUI positive class comprised approximately 30% of the test cohort; AP therefore complements AUROC by directly summarizing precision–recall performance under this class distribution. These comparisons are point estimates; uncertainty intervals and paired statistical tests are not yet included.

### 3.3 Ablation study

We compared one-token representations of 64, 128, 256, and 512 dimensions with a five-token representation containing one 256-dimensional token per modality (Figure. 2). Across seeds 42, 43, and 44, the 256-dimensional shared vector achieved the highest mean validation performance for BMI (*R*^2^ = 0.292), general cognition (*R*^2^ = 0.268), and SUI (AUROC = 0.623). The 64-dimensional vector achieved the highest mean internalizing *R*^2^ (0.022), and the 128-dimensional vector achieved the highest mean externalizing *R*^2^ (0.009). The one-token 256-dimensional representation exceeded the five-token 256-dimensional representation on the mean validation score for all five outcomes. Because the five-token model also introduces task-level attention, this comparison changes both representation structure and pooling rather than token count alone. Differences are descriptive and were not tested for statistical significance. The held-out test partition was evaluated during this ablation.

**Fig 2.**
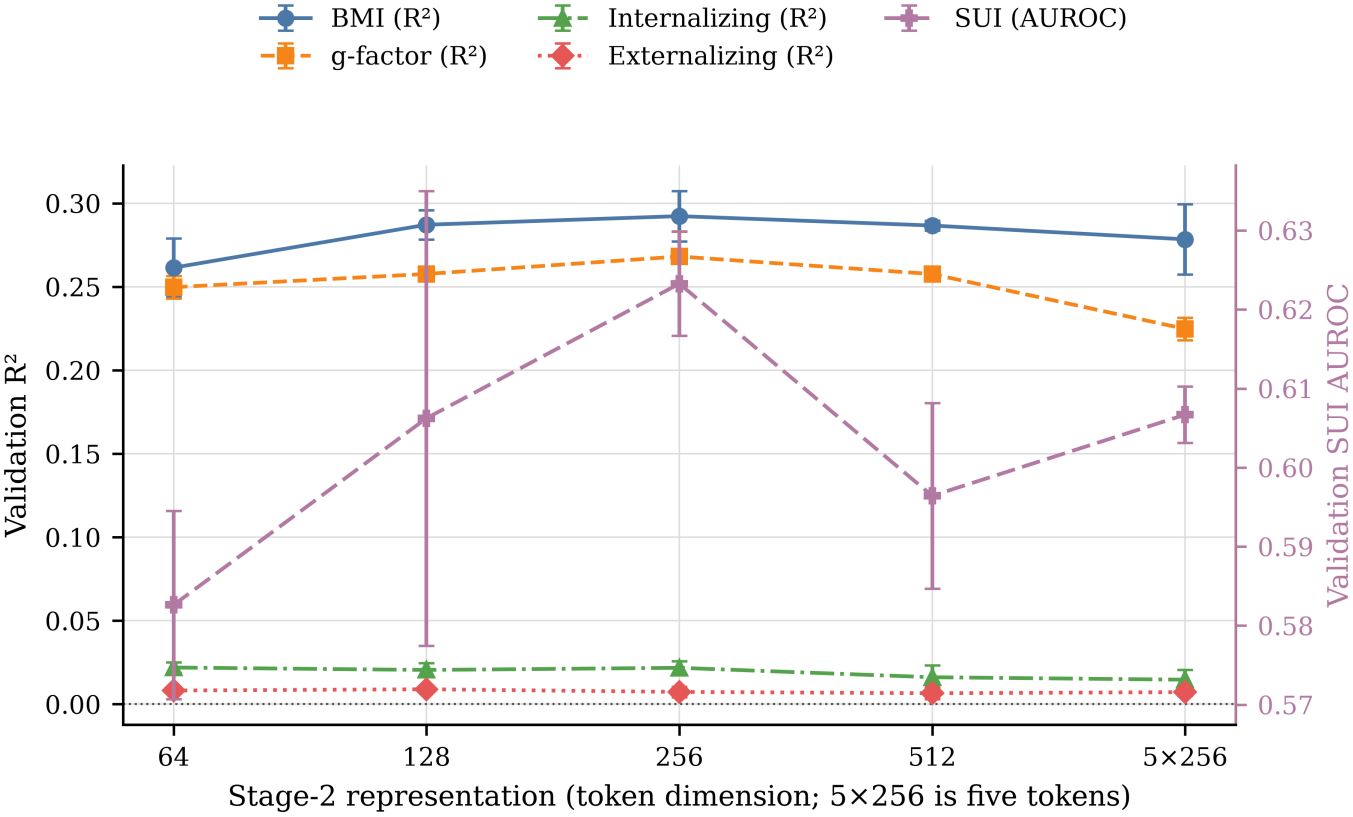
Stage-3 validation performance across Stage-2 representations. Error bars indicate mean ± standard deviation across three seeds. Continuous outcomes are reported as *R*^2^ and SUI as AUROC; 64–512 denote shared-token dimensions and 5 × 256 denotes modality-summary tokens with task-level attention.

### 3.4 Modality contribution and missing-modality robustness

Exact coalition evaluation characterized both predictive reliance on individual modalities and robustness when a modality was unavailable. *M* denote the five modalities and let *v*(*S*) be the performance of the validation-selected model on the fixed held-out test cohort when only coalition *S* ⊆ *M* was retained. Pearson correlation was used for the four regression outcomes and ROC AUC for SUI. The exact Shapley value of modality *j* was

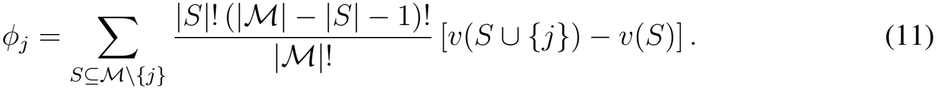

We evaluated all 2^5^ = 32 modality coalitions while retaining all available baseline, year-2, and year-4 observations for each selected modality. The empty coalition was represented by the model’s zero Stage-2 input while the test cohort remained unchanged. If constant regression predictions made Pearson correlation undefined, the coalition value was set to zero to represent no ranking signal. We report the signed Shapley percentage 100*ϕ*_*j*_*/*[*v*(M) − *v*(∅)], which sums to 100% within each outcome. To quantify robustness to omission of modality *j*, we additionally calculated the percentage of full-to-empty predictive gain retained by the other four modalities,

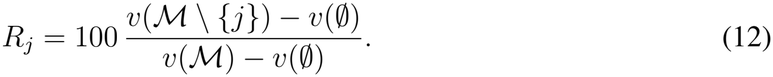

The Shapley and leave-one-modality-out analyses provided complementary evidence on both modality importance and cross-modal compensation (Figure. 3). Structural MRI contributed most strongly to BMI prediction, accounting for 51.6% of the Shapley attribution. After removing sMRI, the remaining modalities still retained 63.9% of the full predictive gain, indicating that part of the information carried by sMRI was also represented by the other modalities through the learned multimodal fusion. A similar pattern was observed for genomics in general cognition and internalizing, where genomics showed the largest Shapley contributions, yet substantial performance was preserved after its removal. These findings suggest that LUMEN does not rely exclusively on a single modality, but instead learns shared and complementary information across modalities such that available data sources can partially compensate when one input is missing. For BOLD and Fitbit, omission generally preserved most of the full-model performance, consistent with a larger degree of information overlap with the remaining modalities. In one case, BOLD omission for internalizing yielded 100.3% retention, meaning that the point estimate after removing BOLD was slightly higher than that of the full multimodal model. This small value above 100% should not be interpreted as additional retained information; rather, it indicates that removing BOLD produced a marginal improvement in predictive performance, likely reflecting redundancy or noise in that modality for this outcome.

**Fig 3.**
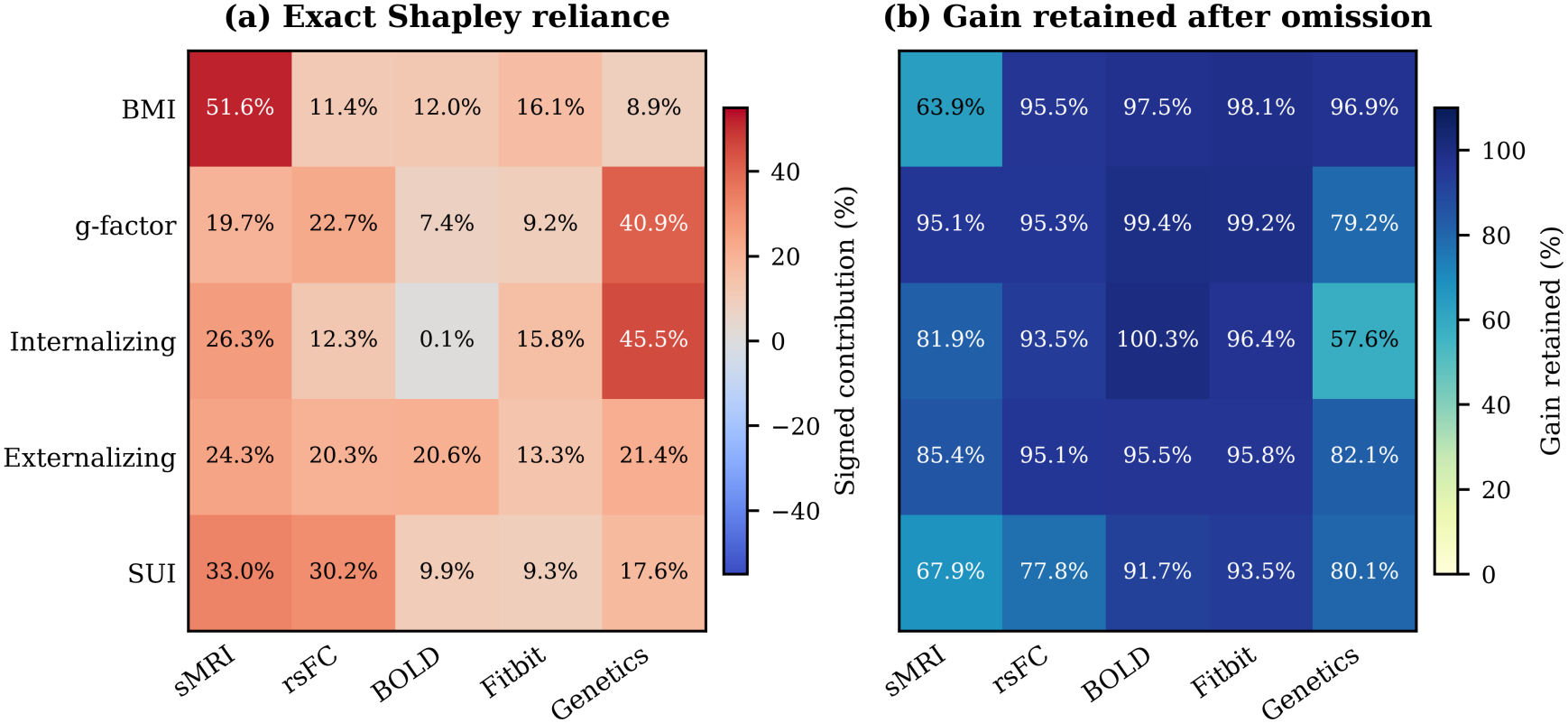
Modality contribution and missing-modality robustness on the held-out test cohort. (a) Shapley attribution quantifies each modality’s contribution. (b) Leave-one-modality-out retention measures performance preserved by the remaining modalities. Regression outcomes use Pearson correlation and SUI uses AUROC.

### 3.5 Sensitivity analysis adjusting for demographic and socioeconomic covariates

Table 2 reports the incremental predictive value of the LUMEN multimodal representation after adjustment for demographic and socioeconomic covariates. The analysis used the downstream models selected according to validation-set performance. Let **D** denote the demographic covariates, comprising age and sex; **S** denote the baseline socioeconomic status (SES) covariates, comprising household income, caregiver education, financial hardship, and neighborhood Area Deprivation Index (ADI) percentile; and **M** denote the LUMAN multimodal representation. The incremental performance from adding **M** was defined as

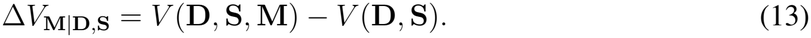

where *V* (*X*) denote the predictive performance. On the held-out test set, the addition of **M** yielded an incremental *R*^2^ of 0.318 for BMI (95% CI, 0.261–0.373) and 0.113 for the *g*-factor (95% CI, 0.084–0.143). The estimated increments were 0.011 for internalizing symptoms (95% CI, −0.011 to 0.035) and 0.019 for externalizing symptoms (95% CI, −0.0004 to 0.039). For substance-use initiation, the addition of **M** yielded an incremental area under the receiver operating characteristic curve of 0.026 (95% CI, −0.003 to 0.057).

## 4 Discussion

With LUMEN, we developed a longitudinal multimodal foundation framework for learning unified representations from incomplete neuroimaging, wearable, and genomic data. The framework first learns modality-specific representations using self-supervised objectives tailored to the structure of each data source, and then maps these representations into a shared latent space for longitudinal and cross-modal fusion. Visit-level information is aggregated within each modality before the modality summaries are combined into a unified participant representation, which is subsequently adapted to multiple downstream tasks. This hierarchical design allows LUMEN to preserve modality-specific information while learning shared representations across modalities and time without requiring complete observations for every participant.

The results further indicate that the value of multimodal integration is outcome dependent. Although the multimodal LUMEN achieved the strongest performance for most downstream tasks, structural MRI remained the best-performing input for BMI. This pattern was consistent with the Shapley analysis, which assigned the largest contribution to sMRI for BMI, suggesting that structural information provides a particularly strong signal for this outcome. In contrast, genomic information contributed most strongly to general cognitive ability, whereas resting-state functional connectivity showed a larger contribution to substance-use initiation. The attribution profiles differed across outcomes, indicating that the unified representation relies on different combinations of imaging, wearable, and genomic information for different phenotypes. Leave-one-modality-out analyses also showed that predictive performance was often preserved when an individual modality was unavailable, suggesting that shared information across modalities enabled the remaining inputs to partially compensate for the missing data source.

The demographic and socioeconomic sensitivity analysis provided a complementary view of these findings. Although genomics showed the largest Shapley contribution for general cognitive ability, the incremental predictive value of the multimodal representation after adjustment for age, sex, household income, caregiver education, financial hardship, and neighborhood deprivation was more modest. This suggests that prediction of general cognitive ability reflects not only genomic information but also variation shared with demographic and socioeconomic context. More broadly, the persistence of additional predictive value after covariate adjustment indicates that LUMEN captures information beyond these measured factors, while the reduced increments for some outcomes highlight the contribution of non-imaging and non-genomic influences to individual differences in development.

Adjustment for demographic and socioeconomic covariates provided a complementary assessment of the information represented by LUMEN. General cognitive ability showed relatively strong predictive performance, with genomics receiving the largest Shapley contribution for this outcome. However, the incremental gain from the multimodal representation was more modest after accounting for age, sex, household income, caregiver education, financial hardship, and neighborhood deprivation. This suggests that general cognitive ability reflects contributions from multiple modalities and contextual factors, despite the larger relative contribution of genomics. More broadly, the persistence of incremental predictive value after covariate adjustment indicates that LUMEN captures information beyond the measured demographic and socioeconomic factors, whereas smaller increments for some outcomes point to a larger contribution from contextual influences not represented directly in the current model.

Several limitations should be considered. First, downstream evaluation was restricted to the ABCD cohort and therefore covers a relatively narrow period of adolescence. Although additional lifespan neuroimaging datasets were incorporated during modality-specific pretraining, the present experiments do not establish generalization across the lifespan, and evaluation in independent pediatric, adult, and aging cohorts will be necessary. Second, the current structural imaging analysis is limited to T1-weighted MRI, leaving other structural contrasts and imaging modalities for future extension. Third, the downstream tasks represent only a subset of developmental phenotypes, and generalization to clinical disorders and other disease-specific outcomes remains to be established. Final, the present attribution analysis focuses on modality-level contribution rather than the contribution of individual visits. Future work should explicitly quantify time-specific contributions and distinguish information that is stable across development from information that emerges at particular developmental stages.

## 5 Conclusion

We presented LUMEN, a longitudinal multimodal foundation learning framework that integrates neuroimaging, wearable, and genomic data under incomplete and irregular observations. By combining modality-specific self-supervised encoders with hierarchical longitudinal and cross-modal fusion, LUMEN learns a unified participant representation that can be transferred across multiple downstream outcomes without task-specific multimodal fusion. Prospective evaluation in the **ABCD** cohort showed that the relative value of each modality varies across outcomes, while multimodal integration can preserve predictive information when individual modalities are unavailable. Shapley attribution and leave-one-modality-out analyses further provided an interpretable view of modality-specific contributions, redundancy, and cross-modal compensation. Sensitivity analyses further showed that the multimodal representation retained predictive value after adjustment for demographic and socioeconomic covariates. Together, these results support LUMEN as a unified and interpretable framework for longitudinal multimodal representation learning and prospective prediction in heterogeneous biomedical data.

## Data Availability

The data used in this study were obtained from the Adolescent Brain Cognitive Development (ABCD) Study and are available through the National Institute of Mental Health Data Archive (NDA; https://nda.nih.gov/abcd). Access to the data is subject to approval of a data access request and compliance with the applicable data use agreements. Qualified researchers may obtain access to the data through the NDA following the established application procedures.

https://abcdstudy.org/

## Appendix A: Datasets

We gather data across 1-100 years from 10 publicly available datasets. The detailed dataset information is as follows:

- **ABCD: Adolescent Brain Cognitive Development Study**^22^ is a large-scale, longitudinal neuroimaging and behavioral study tracking brain development and child health in over 10,000 U.S. children aged 9–10 years. Participants were enrolled at ages 9–10 and are being followed into their early 20s. We collected 30,893 T1-weighted structural MRI scans, 30,893 resting-state fMRI scans, 17,145 task-fMRI BOLD scans, 6,532 eligible seven-day Fitbit windows, and genotype data from 11,670 participants.
- **ABIDE-I: Autism Brain Imaging Data Exchange**^36^ is a cross-sectional multi-site initiative that shares resting-state fMRI and structural MRI data from individuals with autism and typically developing controls. We collected 1102 subjects of T1-weighted images spanning 6 - 64 years.
- **ADHD-200: ADHD-200 Global Competition**^37^ is a cross-sectional multi-site dataset sharing resting-state fMRI and structural MRI data to identify biomarkers of Attention Deficit Hyperactivity Disorder (ADHD). We collected 869 subjects of T1-weighted images spanning 7 - 26 years.
- **ADNI: Alzheimer’s Disease Neuroimaging Initiative**^38^ is a longitudinal, multi-site study designed to develop clinical, imaging, genetic, and biochemical biomarkers for early detection and tracking of Alzheimer’s disease. We collected 50 subjects of T1-weighted images spanning 60-96 years.
- **BCP: Baby Connectome Project**^39^ is a longitudinal neuroimaging study aiming to map early brain development and connectivity from infancy through early childhood. We collected 2126 subjects with 2406 T1-weighted images.
- **HBN: Healthy Brain Network**^40^ is a cross-sectional transdiagnostic pediatric study collecting neuroimaging, behavioral, cognitive, and genetic data to better understand mental health and learning disorders. We collected 1729 subjects spanning 5 - 22 years, with 1698 T1-weighted images.
- **HCP-A: Human Connectome Project – Aging**^41^ is a cross-sectional dataset focused on understanding brain connectivity and aging across the adult lifespan. We collected 725 subjects spanning 36 - 100 years, with 725 T1-weighted images.
- **HCP-D: Human Connectome Project – Development**^42^ is a cross-sectional study examining brain development and connectivity from childhood through young adulthood. We collected 652 subjects spanning 6 - 22 years, with 652 T1-weighted images.
- **HCP-YA: Human Connectome Project – Development**^43^ is a cross-sectional study to map the healthy human connectome by collecting and freely distributing neuroimaging and behavioral data on 1,200 normal young adults, aged 22-35.
- **PING: Pediatric Imaging, Neurocognition, and Genetics**^44^ is a cross-sectional study designed to assess brain development and its genetic and environmental influences in children and adolescents. We collected 754 subjects spanning 0 - 22 years, with 752 T1-weighted images.

## Appendix B: Implementations details

### B.1 Modality-specific Encoders

#### Structural MRI

We adapt the masked image modeling framework^11, 25, 45^ to learn representations that capture complementary local and global anatomical information. A shared convolutional encoder composed of residual blocks processes two spatial scales for each scan: a randomly sampled local subvolume *x*^*local*^ and the downsampled full brain volume *x*^*global*^, both with a size of 96^3^. We set the patch size for 3D MAE training as 8^3^ for local patch and 4^3^ for downsampled 3D volume, respectively, of which 70% are randomly masked during pretraining. The visible patches are encoded jointly with a lightweight reconstruction decoder, which is optimized to recover only the masked image regions.

Reconstruction is optimized only over masked patches. For scale *s* ∈ {local, global}, the masked reconstruction loss is

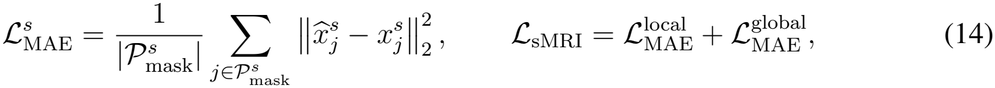

where 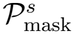 is the set of masked patches at scale *s*. The residual encoder is followed by the pretrained residual refinement block and global average pooling, producing a 512-dimensional representation for each available visit. Further architectural details are provided in Table 6.

**Table 6.** Encoder–decoder pipelines. ×*L* denotes *L* repeated blocks, *h* denotes attention heads, and CA denotes channel attention.

| Module | Encoder pipeline | Pretraining decoder/head |
|---|---|---|
| sMRI | T1w → 3D ResNet ×2 → refinement ×2 + CA → pooling → 512-D | Local/global 3D reconstruction |
| rsFC | 352 × 352 → linear 256 → Transformer ×4 (8*h*) → mean pooling → 256-D | MLP: 256 → 256 → 352 |
| BOLD | 3,660 patches → linear 256 + [CLS] → Transformer ×4 (8*h*) → 256-D | Linear 128 → Transformer ×2 (4*h*) → 20; contrastive head → 64-D |
| Fitbit | 168 × 18 → linear 128 + [CLS] → Trans-former ×4 (4*h*) → 128-D | Contrastive head: 128 → 128 → 64 |
| Genetics | 1,759 × 64 → latent cross-attention (32 queries, 8*h*) → Transformer ×4 → 32 × 256 | Query cross-attention → linear 256 → 64 |
| Fusion | Stage-1 tokens → modality-query attention (8*h*) → five summaries + [FUSE] → Trans-former ×8 (8*h*) → 256-D | [FUSE] + target ID → linear 128 → Trans-former ×4 (4*h*) → modality head |

#### Resting-state functional connectivity

For resting-state functional MRI, we use a masked connectivity modeling framework to learn representations of whole-brain functional organization.^26^ Each scan is represented by a symmetric 352 × 352 resting-state functional-connectivity (rsFC) matrix *C*. Missing edges are imputed using means estimated from the training partition, after which the correlations are Fisher transformed and standardized within each scan. Each ROI row is linearly projected and combined with a learned ROI embedding. A four-layer, eight-head Transformer processes the resulting 352 ROI tokens, and mean pooling followed by a projection head produces a 256-dimensional representation for each available visit.

During self-supervised pretraining, 30% of ROIs are selected uniformly at random. To prevent a masked connection from remaining visible through matrix symmetry, both the corresponding rows and columns are removed from the encoder input. Let *P*_mask_ denote the set of masked ROIs and 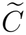 the symmetrically masked matrix, where 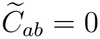 if *a* ∈ *P*_mask_ or *b* ∈ *P*_mask_. A lightweight decoder reconstructs the connectivity profile of each masked ROI, and reconstruction error is evaluated only for the masked rows:

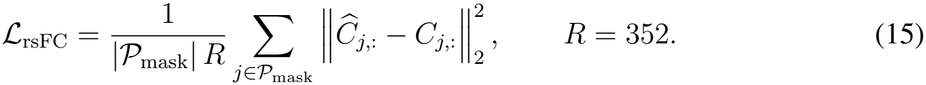

This symmetric masking strategy forces the encoder to infer the withheld connectivity profiles from interactions among the remaining ROIs.

#### Task-fMRI BOLD

We combine masked time-series modeling with contrastive learning to capture both local and scan-level BOLD dynamics.^26, 27^ Each scan is organized as 366 regional time series and standardized separately within each region. We sample a 200-time-point window and divide each regional series into ten nonoverlapping patches of 20 time points, producing 3,660 region time tokens.

For masked pretraining, 75% of the tokens are removed uniformly at random. A learned classification token is prepended to the visible tokens, which are processed by four pre-normalized Transformer blocks with eight attention heads, a 1,024-dimensional feed-forward layer, and dropout of 0.1. The classification-token output is the 256-dimensional visit representation. The lightweight decoder first projects visible tokens to 128 dimensions, restores the masked positions using a learned mask token, and applies two Transformer blocks with four attention heads before predicting the 20 BOLD values in each patch.

Reconstruction uses mean-squared error over masked patches only, and the complete BOLD objective adds the normalized temperature-scaled cross-entropy term:

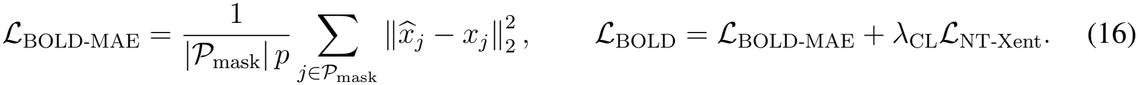

Here, *P*_mask_ denotes the masked region–time patches and *p* = 20 is the number of time points in each patch. The term ℒ_NT-Xent_ is a contrastive loss applied to the projected classification-token representations of two independently sampled windows from the same scan. For each representation, the other window from the same scan is treated as its positive example, whereas windows from all other scans in the minibatch are treated as negative examples. For a minibatch of *B* scans, let *z*_*q*_ denote one of the 2*B* normalized projected representations and let 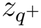 denote its positive representation. The contrastive loss is

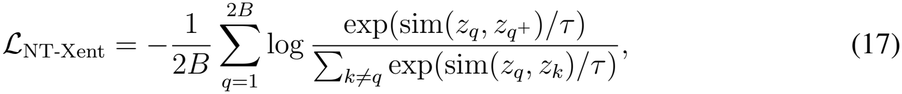

where 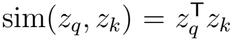 is cosine similarity because the representations are *L*_2_ normalized, and *τ* = 0.1 controls the concentration of the similarity distribution. Minimizing this loss increases agreement between two temporal windows from the same scan and decreases their similarity to windows from other scans. We set the contribution of this contrastive term to *λ*_CL_ = 0.1.

***Fitbit-derived wearable data*** For wearable activity, we use contrastive sequence modeling to learn representations that are robust to irregular wear and missing hourly measurements.^16, 27^ Fitbit records from each protocol visit are aligned to a fixed seven-day grid of 168 hours. We use nine hourly variables—steps, calories, activity intensity, metabolic equivalent, heart rate, and minutes in wake, light, deep, and rapid-eye-movement sleep—standardized using statistics estimated from the training partition. Missing hours remain at their original temporal positions, and each hourly token concatenates the nine standardized values with nine binary missingness indicators. A four-layer, four-head Transformer combines these tokens with fixed sinusoidal hour encodings, and a learned classification token produces a 128-dimensional representation for each available visit.

Two independently corrupted views of the same seven-day window are generated by masking 15% of the hourly tokens in each view. The encoder and a temporary projection head are optimized using the NT-Xent form of the InfoNCE loss. For a minibatch containing *B* paired windows, let *z*_*q*_ denote one of the 2*B* normalized projected representations and 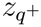 its paired view. The Fitbit pretraining loss is

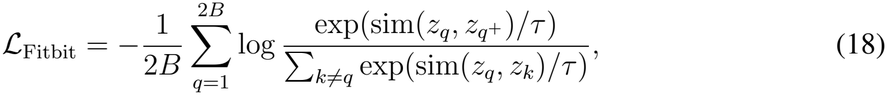

where sim(·, ·) is cosine similarity and *τ* is the temperature parameter. The projection head is discarded after pretraining. Retaining the complete hourly grid prevents genuine temporal gaps from being compressed into an artificial contiguous sequence.

***Genome-wide genetic*** Genotype data were restricted to single-nucleotide polymorphisms (SNPs) on chromosomes 1–22. Quality control was performed using only participants in the training partition. SNPs were retained if they had a minor-allele frequency of at least 0.01, a missing-data rate no greater than 0.05, and nonzero dosage variance. The retained SNPs were ordered by chromosome and genomic position and divided into consecutive groups containing no more than 256 SNPs. Each group was restricted to a single chromosome. Missing genotype dosages were imputed using the corresponding mean dosage calculated from the training participants and subsequently standardized using training-partition statistics.

PLINK coordinates are lifted from GRCh37 to GRCh38. Reference and alternate alleles are verified against the chromosome-specific imputed VCF, and each 1,000-base reference context is extracted from the GRCh38 reference genome with the SNP at its center. The alternate context is constructed by substituting the verified alternate allele at the central position. Strand complements are resolved when possible; strand-ambiguous A/T and C/G SNPs and variants with unresolved allele orientation are excluded. PLINK dosages are flipped when necessary so that they consistently count the verified alternate allele.

Reference and alternate contexts are passed separately through the externally pretrained Nucleotide Transformer.^17^ The model is loaded with its pretrained parameters, and no Nucleotide Transformer parameter is updated. We take the layer-12 outputs, omit the first special token, and average the remaining token representations to obtain one 512-dimensional vector for each allele context. Their alternate-minus-reference difference is saved for every usable SNP. Incremental principal-component analysis is fitted to 394,227 such sequence-effect vectors and projects them from 512 to 64 dimensions, retaining 93.7% of their variance. This PCA summarizes sequence-model effects and is not a subject-ancestry adjustment.

For each participant and region, missing dosages are first replaced by the corresponding training mean, allele orientation is corrected, and dosages are standardized using master-training-partition statistics. The regional feature is the standardized-dosage-weighted sum of projected SNP effects divided by the square root of the number of embedded SNPs in that region. This produces 1,759 chromosome-ordered regional features per participant, each with 64 channels. The resulting features are again standardized using master-training-partition statistics before masked autoencoder training.^28^

Let *S*_*r*_ be the usable SNPs in region *r, d*_*i,l*_ the standardized alternate-allele dosage for participant *i*, 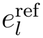 and 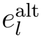 the mean-pooled layer-12 sequence representations, and *P* (·) the 64-dimensional principal-component projection. The sequence effect and regional feature are

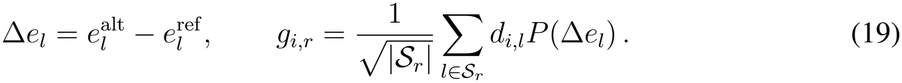

The masked regional autoencoder first projects each 64-dimensional feature to 256 dimensions and adds a learned region embedding. During each update, 40% of regions are hidden. Thirty-two learned latent queries cross-attend to the visible regions using eight attention heads, followed by four pre-normalized latent Transformer blocks with 1,024-dimensional feed-forward layers and dropout of 0.1. For every masked region, its learned region embedding acts as a decoder query that cross-attends to the 32 latent tokens. A linear head predicts the original 64-dimensional regional feature, and the loss is the mean Smooth L1 error over masked regions only.

For masked-region set *P*_mask_, genetic feature dimension *D*_*g*_ = 64, and element-wise Smooth L1 penalty *ρ*(·), the reconstruction objective is

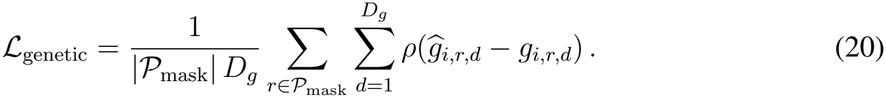

Only master-training participants update the genetic masked autoencoder, and master-validation reconstruction loss selects the checkpoint. Genetic pretraining uses AdamW with an initial learning rate of 3 × 10^*−*4^ and weight decay of 10^*−*4^, cosine learning-rate decay, a batch size of 8, gradient clipping at 1.0, and early stopping after 50 epochs without validation improvement, with a maximum of 5,000 epochs. At extraction, no artificial region masking is applied. The decoder is removed, while all 32 latent tokens of dimension 256 are preserved in their fixed learned-query order for Stage 2.

### B.2 Longitudinal Multimodal Fusion

#### Inputs and hierarchical aggregation

Stage 2 follows the five frozen modality-specific encoders described above. Each available sMRI scan contributes one 512-dimensional vector; rsFC and BOLD each contribute one 256-dimensional vector per available visit; Fitbit contributes one 128-dimensional vector per eligible visit; and the time-invariant genetic encoder contributes 32 ordered 256-dimensional latent tokens per participant. Separate learned linear layers project all five input types to 256 dimensions. Learned modality embeddings identify rsFC, Fitbit, sMRI, BOLD, and genetics, while learned visit embeddings identify Y0, Y2, Y4, Y6, or the visit-neutral genetic input. A learned slot embedding additionally preserves the order of the genetic latent tokens. All input dimensions are standardized separately by modality using means and standard deviations fitted only to master-training tokens.

Within each modality, a modality-specific learned query attends to all available projected tokens through a shared eight-head attention layer. Thus, the imaging and wearable summaries integrate the available longitudinal visits, whereas the genetic summary integrates the 32 ordered latent tokens. The attention mask excludes padding and naturally unavailable visits. The resulting sequence contains at most five 256-dimensional modality summaries, one for each represented modality; an unavailable modality contributes no summary to cross-modal attention.

#### Fusion encoder and reconstruction decoder

A learned fusion token is prepended to the modality-summary sequence. The fusion encoder comprises eight pre-normalized Transformer layers with eight attention heads, a 1,024-dimensional feed-forward sublayer, and dropout of 0.1. A final layer normalization is applied, and the state at the fusion-token position is the single 256-dimensional task-independent participant representation. The modality summaries remain internal contextual states and are not supplied separately to the primary downstream task.

The decoder is used only during self-supervised Stage-2 pretraining. For every reconstruction target, the fusion-token state is repeated and combined with the target’s modality, visit, and genetic-slot identities before projection from 256 to 128 dimensions. A four-layer pre-normalized Transformer decoder then uses four attention heads, a 512-dimensional feed-forward sublayer, and dropout of 0.1. Separate linear reconstruction heads map the decoder state back to the native Stage-1 dimension of each modality. This routing forces every masked reconstruction through the shared fusion-token state rather than through a modality-specific bypass.

Artificial masking is sampled separately within each represented modality at a rate of 0.60, giving token-rich genetics the same expected per-token masking rate as the other modalities. Each participant has at least one masked target, and at least one token remains visible whenever more than one token is available. Masked positions retain their modality, visit, and slot identities; naturally missing observations are absent and attention-masked. Smooth L1 reconstruction error is first averaged within each represented modality and then averaged equally across modalities, preventing modalities with more tokens or larger native dimensions from dominating the optimization objective.

#### Fusion-development cohort and optimization

The completed fusion run used the family-safe master participant split and no downstream phenotype labels. A participant was eligible with at least two total Stage-1 tokens; the requirement did not enforce complete visits or multiple distinct modalities. The optimization set contained 9,476 participants and the label-free validation set contained 1,184. Training used AdamW with a batch size of 128, an initial learning rate of 3 × 10^*−*4^, weight decay of 10^*−*4^, cosine learning-rate decay, gradient-norm clipping at 1.0, and random seed 42.

Table 6 summarizes the encoder–decoder architecture across Stage 1 and Stage 2. Reconstruction decoders and contrastive projection heads are used only for self-supervised pretraining and are removed before downstream representation extraction.

## Appendix C: Complementary results

We repeated the downstream comparison at an earlier prediction horizon, restricting every visit-based representation to Y0 and Y2 and predicting the Y4 outcome in Table 7. All rows used the same family-safe master split, task-specific participants, training-partition normalization, validation-based model selection, and one-time held-out test evaluation. The train/validation/test sample sizes were 7,066/865/880 for BMI, 5,654/681/698 for general cognition, 7,626/945/947 for both symptom scales, and 4,647/563/587 for SUI. LUMAN-Frozen used the fitted nonlinear head on the fixed Stage-2 representation. LUMAN-FT continued from that fitted predictor; validation selected updated Stage-2 checkpoints for BMI and general cognition and retained the epoch-0 frozen initialization for internalizing, externalizing, and SUI.

**Table 7.** Prospective Y0/Y2-to-Y4 test performance. Continuous outcomes are reported using *R*^2^ and RMSE, and SUI using AUROC and AP. LUMEN-Frozen trains only the prediction head, whereas LUMEN-FT updates the fusion pretrained model when supported by validation performance. Blank entries denote incomplete experiments; **bold** indicates the best completed result.

|  |  | BMI |  | g-factor |  | Internalizing |  | Externalizing |  | SUI |  |
| Method | Input | *R*<sup>2</sup> | RMSE | *R*<sup>2</sup> | RMSE | *R*<sup>2</sup> | RMSE | *R*<sup>2</sup> | RMSE | AUROC | AP |
|---|---|---|---|---|---|---|---|---|---|---|---|
| BrainMVP | sMRI | 0.103 | 1.160 | 0.006 | 1.453 | −0.001 | 11.063 | −0.006 | 9.771 | 0.513 | 0.186 |
| BrainHarmonix-S | sMRI | 0.189 | 1.135 | −0.020 | 1.474 | −0.043 | 11.055 | −0.017 | 9.601 | 0.564 | 0.201 |
| LUMAN-S | sMRI | **0.398** | **0.951** | 0.163 | 1.333 | 0.009 | 11.011 | 0.013 | 9.682 | 0.621 | 0.250 |
| BrainGraph | rsFC | 0.038 | 1.201 | 0.078 | 1.399 | 0.001 | 11.055 | −0.009 | 9.785 | 0.607 | 0.250 |
| BrainMass | rsFC | 0.003 | 1.223 | −0.012 | 1.465 | 0.000 | 11.058 | 0.002 | 9.735 | 0.506 | 0.193 |
| LUMAN-rsFC | rsFC | 0.094 | 1.166 | 0.144 | 1.348 | 0.001 | 11.057 | −0.008 | 9.782 | 0.626 | **0.264** |
| BrainLM | BOLD | 0.011 | 1.218 | 0.021 | 1.442 | −0.026 | 11.202 | −0.015 | 9.815 | 0.529 | 0.184 |
| BrainJEPA | BOLD | 0.002 | 1.224 | −0.015 | 1.468 | −0.020 | 11.171 | −0.009 | 9.785 | 0.532 | 0.189 |
| BrainHarmonix-F | BOLD | 0.014 | 1.217 | 0.001 | 1.456 | −0.012 | 11.128 | −0.012 | 9.801 | 0.452 | 0.154 |
| LUMAN-BOLD | BOLD | 0.084 | 1.172 | 0.001 | 1.456 | −0.030 | 11.224 | 0.012 | 9.686 | 0.477 | 0.181 |
| LUMAN-Fitbit | Fitbit | 0.179 | 1.110 | 0.043 | 1.425 | 0.005 | 11.035 | 0.005 | 9.718 | 0.578 | 0.228 |
| GWAS-top-SNP | Genetics | 0.065 | 1.185 | 0.170 | 1.327 | 0.009 | 11.010 | −0.001 | 9.748 | 0.518 | 0.192 |
| LUMAN-Genetic | Genetics | 0.063 | 1.186 | 0.225 | 1.282 | 0.006 | 11.026 | −0.028 | 9.879 | 0.579 | 0.243 |
| BrainHarmonizer | sMRI+BOLD | 0.267 | 1.049 | 0.119 | 1.367 | −0.010 | 11.115 | −0.005 | 9.766 | 0.546 | 0.205 |
| LUMAN-Frozen | Multimodal | 0.312 | 1.016 | **0.254** | **1.258** | **0.025** | **10.920** | **0.029** | **9.602** | **0.642** | 0.256 |
| LUMAN-FT | Multimodal | 0.370 | 0.97 | **0.254** | **1.258** | **0.025** | **10.920** | **0.029** | **9.602** | **0.642** | 0.256 |

## Code and Data Availability

Code is available at https://github.com/rlu25/LUMEN. ABCD data are available to qualified investigators through authorized data-access mechanisms and cannot be redistributed with this manuscript.

## Acknowledgments

This work was supported by NIH grants R00HD103912.

**Ruiying Liu** is a postdoctoral fellow in the Department of Biomedical Informatics at Emory University. She received her BS degree in electrical engineering from Nankai University and her MS and PhD degrees in electrical engineering from the University at Buffalo. Her research focuses on artificial intelligence for medical imaging, including multimodal foundation models, longitudinal neuroimaging, fetal and infant MRI, image reconstruction, segmentation, and quantitative MRI.

**Dingyi Zhang** is a master’s student in the Department of Computer Science at Emory University.

**Yun Wang** is an Assistant Professor in the Department of Biomedical Informatics at Emory University School of Medicine, with secondary appointments in Gynecology and Obstetrics and Radiology and Imaging Sciences. She received her PhD in Electrical and Computer Engineering from Auburn University. Her research interests include artificial intelligence, fetal and infant neuroimaging, and early brain development. If she is an IEEE member, we can also add that in the last sentence. Biographies of the other authors are not available.

